# A leakier bucket or a weaker tap? Contraceptive trajectories and flows behind Ethiopia’s plateau, 2016 to 2024–25

**DOI:** 10.64898/2026.12.28.26371637

**Authors:** Tariku Dejene

## Abstract

Modern contraceptive use among married women in Ethiopia rose quickly until 2016 (35%) and was 34.5% in 2024–25. Published figures cannot show whether the plateau reflects women leaving use (a “leaky bucket”), fewer starting, or who women are. We use the reproductive calendars of the 2016 and 2024–25 Ethiopia Demographic and Health Surveys. For all women aged 15–46 and for married women, we estimate monthly flows between modern use, non-use and pregnancy, attribute the difference in implied long-run use to each flow, decompose four flows into composition and coefficient parts, relate uptake after birth to delivery care, and repeat the analysis by residence, including with the urban share fixed at its 2016 level. Estimates are weighted, with bootstrap intervals. Observed use among all women was 20.8% and 20.0% (95% CI of the change −2.7 to 1.3), and changed by 0.9 points (−1.8 to 3.8) among married women. The urban share of women rose from 22.2% to 34.6%. Among rural women implied long-run use fell by 5.0 points (−8.6 to −1.4), through weaker uptake by non-users and more stopping to become pregnant, while observed rural use changed by −1.8 (−4.1 to 0.5); implied urban use rose by 3.2 (−1.3 to 8.0). With the urban share fixed at its 2016 level, implied use fell by 3.1 (−6.1 to −0.1). Uptake right after pregnancy added 2.1 points (1.3 to 2.7). A method within six months of a birth rose from 22.4% to 33.6% as facility deliveries rose from 34.5% to 61.1%, also among rural mothers. The national plateau probably conceals weaker rural use, offset by a rising urban share and by gains after birth tied to facility delivery. A leakier bucket is not shown; an earlier window met our criteria under one classification of stops.

## Introduction

Ethiopia’s expansion of family planning is among the more pronounced changes in reproductive health in sub-Saharan Africa. Modern contraceptive use among married women rose from about 6% in 2000 to 35% in 2016 [1, 2], a period of major investment in primary care through the Health Extension Program [3]. The 2024–25 survey recorded 34.5% [4]. The smaller 2019 mini survey reported about 41% [5], which suggests that change between the two full surveys may not have been monotonic, and a preprint that has not yet been peer reviewed reports a marked slowing of growth after 2015 [6].

Prevalence measured at one time is a stock, and an unchanged level can conceal offsetting changes. Total demand for family planning among married women rose from 45% in 2000 to 58% in 2016 and was about 51% in 2024–25, whereas the share of demand met by modern methods rose from 61% in 2016 to about 68% in 2024–25 [1, 2] (Fig 1). Such published figures cannot identify which women started or stopped using contraception, or when.

**Fig 1.**
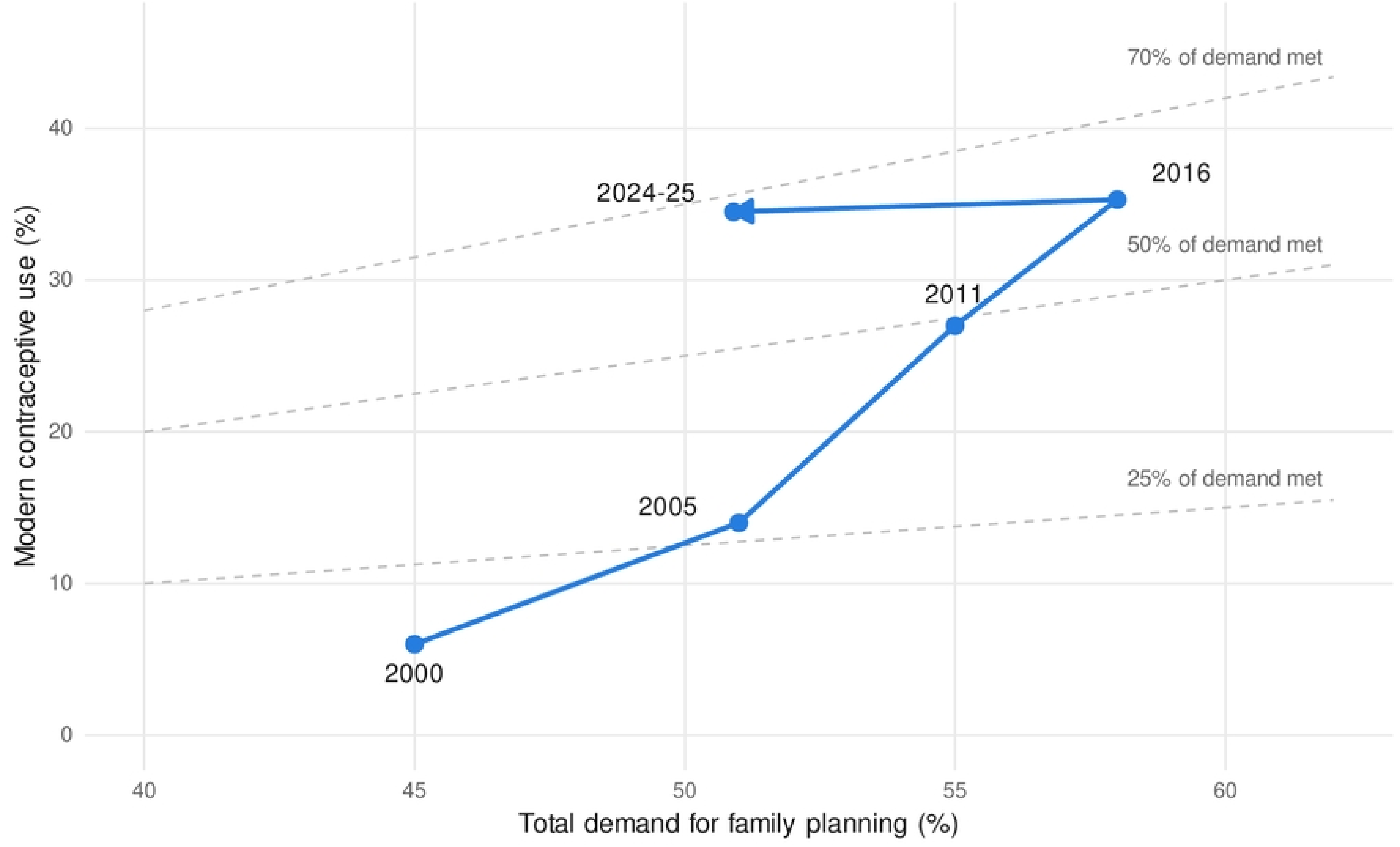
Trajectory of total demand for family planning and modern contraceptive use among currently married women, Ethiopia, 2000 to 2024–25. Dashed lines mark constant shares of demand met by modern methods. Drawn from published survey figures [2].

Lower demand is one candidate explanation. Contraceptive prevalence may change because fertility preferences change or because existing preferences are implemented to a different degree, and most of the past increase across developing countries has been attributed to implementation [7]. The recent fall in total demand in Ethiopia [2] makes a change in preferences plausible. In that case, stopping in order to become pregnant and pregnancy among non-users would be expected to rise without a parallel rise in stopping among women who wish to avoid pregnancy.

A second explanation is greater loss from the pool of users, often described as a leaking bucket. Gains from new users are eroded when existing users stop, which supports strategies directed at women whose need is currently met [8]. Across 36 countries, discontinuation accounted for about one third of unintended recent births [9], and switching promptly is important for women who stop a method while still wishing to avoid pregnancy [10–12]. In Ethiopia, 35% of contraceptive episodes were discontinued within 12 months in 2016 [1] and 39.8% in 2024–25, when the corresponding figures were 45% for injectables, 67% for the pill and 16% for implants [4].

Continuation depends on both users’ experiences and service quality. Side effects, the need for secrecy and poverty have been identified as barriers to continuation in Ethiopia [13], and correlates of discontinuation have been examined with the 2016 survey [14–16]. Quality-of-care frameworks emphasise method choice, information, technical competence, interpersonal relations and follow-up [17, 18]. A meta-analysis from sub-Saharan Africa associated absence of counselling and client dissatisfaction with discontinuation of long-acting methods [19], and better interpersonal quality of counselling predicted continuation in a United States cohort [20].

A third explanation is reduced entry into use. The availability of locally preferred methods at nearby service points is associated with higher odds of modern use in sub-Saharan African settings [21], and stock-outs affect users, providers and facilities [22]. Several events between the two surveys may have affected supply or access. An expansion of the United States global gag rule was followed by stagnation of earlier growth in contraceptive use in Ethiopia, although a causal effect could not be established [23]. Providers and users reported that the COVID-19 pandemic affected the priority, funding and delivery of reproductive health services [24], whereas postpartum family planning use did not decline among women who gave birth in its early months [25]. Armed conflict in Tigray severely disrupted maternal health services [26]. Young people face additional barriers to services [27–29].

A fourth explanation is a change in who the women are, since shifts in age, marital status, education, residence, wealth or region can alter prevalence without any change in the behaviour of comparable women. Previous decompositions in Ethiopia examined the decline in unmet need between 2005 and 2016 [30] and the change in modern use between 2014 and 2019, most of which was attributed to differences in coefficients rather than composition [31]. These explanations are not mutually exclusive.

The months after a birth are a particular point of entry, because women are often in contact with health services then, and global guidance recommends integrating family planning into maternal and child health care [32]. In the 2016 survey, institutional delivery was associated with postpartum contraceptive use [33, 34], and longitudinal data from one Ethiopian region linked family planning counselling during postnatal care with higher uptake [35]. A change in where women give birth could therefore alter uptake after birth even if comparable women behaved as before. Where women live may also matter. In the 2016 survey, community characteristics, among them region, rural residence and community wealth, were associated with contraceptive use [36], and unscheduled discontinuation was more likely in communities with low contraceptive use [15]. A change in national flows may therefore be uneven across communities that differ in contraceptive use, schooling and poverty.

The monthly contraceptive calendar records the movements that prevalence figures summarise [37]. Such histories can be analysed as transitions between states [38, 39] and described through their sequences [40]. The aim of this study is therefore to explain why modern contraceptive use did not increase between these surveys. It estimates the contribution of each movement into and out of modern use to the difference between the two periods, using a multistate framework [38] and a Shapley allocation [41]; assesses whether women who stop while still in need have become more likely to remain without a modern method [8, 10]; determines how far changes in stopping and uptake reflect population composition or differences in rates among comparable women [42, 43]; examines how far the change in uptake after a live birth is matched by changes in delivery care [33, 44]; and examines whether the flows and their changes differ according to the contraceptive use, literacy and poverty of the surrounding enumeration area. Because the urban share of women interviewed rose sharply between the surveys, it also asks whether the national level conceals different movements among rural and urban women, and what the flows would have shown had the urban share not changed.

## Materials and methods

### Data

This is a repeated cross-sectional comparison of the 2016 and 2024–25 Ethiopia Demographic and Health Surveys (EDHS), both stratified two-stage household surveys [1, 4]. We use the women’s files and, for care around each birth, the children’s file in 2016 and the pregnancy and postnatal care file in 2024–25. Each file contains a retrospective reproductive calendar that records pregnancies, births, terminations, contraceptive method and reasons for discontinuation month by month [37]. The women’s files contain 15,683 women in 643 enumeration areas in 2016 and 21,395 women in 797 areas in 2024–25.

### Study population and observation windows

The main analyses use the 24 monthly transitions that end three months before each interview (months 3–26 before interview, from a starting state in month 27), corresponding to roughly 2014–2016 and 2022–2025. Taking the same distance from interview in both surveys is intended to make recall error comparable, although it need not be identical. The most recent months are excluded because early pregnancies may not yet have been recognised. Resumption is studied over months 3–62 before interview. Two denominators are used and kept apart. The published plateau concerns currently married women aged 15–49, whose use is measured at the interview. The monthly analyses cover all women aged 15–46 irrespective of marital status, because women who are not in union also start, stop and become pregnant, and because union status changes within a window; the same analyses are repeated for women who were currently married at interview. Observed use in a window is the mean over months 3–26 before interview and not use at the interview.

### Measures

Modern methods comprise female and male sterilisation, pill, intrauterine device (IUD), injectables, implants, male and female condoms, diaphragm, emergency contraception, lactational amenorrhoea, standard days method, and foam or jelly and other modern methods. In each month a woman occupies one of three states: using a modern method (*U*), neither using a modern method nor pregnant (*N* , which includes use of traditional methods), or pregnant, including the month of birth or termination (*P*) (Fig 2). Exits from modern use are classified by the recorded reason as to become pregnant; reduced need (infrequent sex, difficulty becoming pregnant or menopause, or marital dissolution); or still in need (all other reasons, including method failure, side effects, access, cost, partner disapproval and unknown reasons). Method failure here means the calendar reason code for becoming pregnant while using; it is part of the last group and is examined in a sensitivity analysis. A direct change between modern methods is counted as switching and remains within *U* . The 2024–25 calendar contains a reason code that does not occur in 2016 (code M, heavy bleeding); like side effects, it is a method-related reason and is classified as still in need in every analysis. Exits with no recorded reason, found only in 2024–25, are also classified as still in need, and the alternative is examined as a sensitivity analysis.

**Fig 2.**
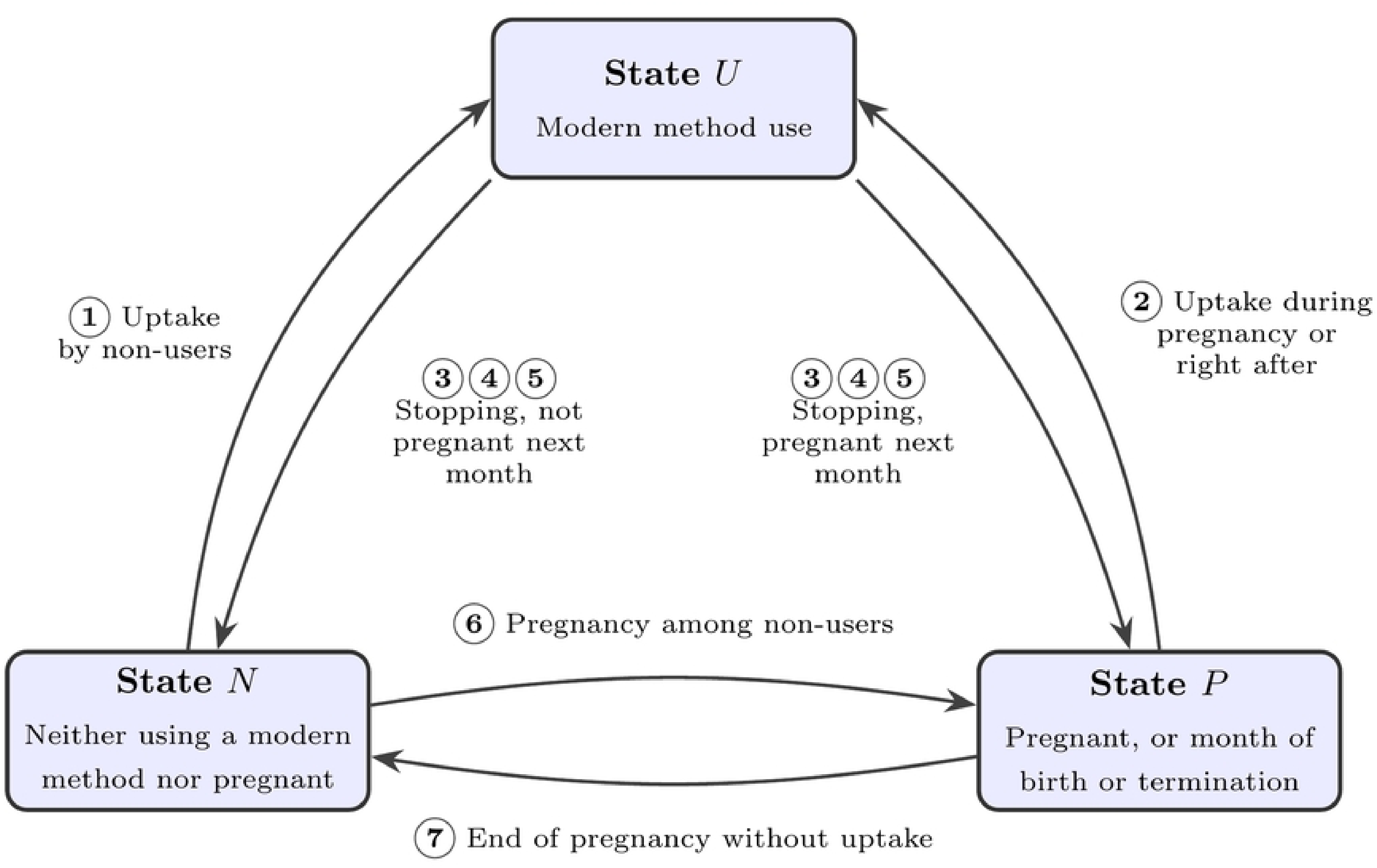
Monthly states and flows used in the attribution analysis. Flows 1 to 7 are those whose contributions to the change in implied long-run use are attributed. Every state may also continue unchanged from one month to the next.

The individual covariates in the multivariable models of monthly flows are age group at the month observed (15–19, 20–24, 25–29, 30–34, 35–39 and 40–46), parity, union status, urban or rural residence, education, wealth and region. Parity is the number of births before the month in which a transition starts (none, 1–2, 3–4, 5 or more), taken from the birth dates in the women’s file, so that the month a pregnancy ends has the same parity as the months of that pregnancy. Union status distinguishes women who had not entered a first union by that month, women who had and were in union at interview, and women who had and were no longer in union at interview; the last group is therefore defined partly by events after the month observed. Residence, education and wealth are measured at interview. The regions created from the former Southern Nations, Nationalities and Peoples’ Region are recombined so that both surveys use the same eleven categories.

Household wealth is measured by the continuous DHS wealth index factor score [45], standardised within each survey to a weighted mean of zero and a standard deviation of one. It therefore measures a woman’s relative position, not a change in living standards between surveys. Three community variables describe the enumeration area. Each is a weighted share among the *other* women interviewed in the same area, so that a woman’s own value does not enter her area’s value: the share using a modern method among women aged 15–46 at the start of the observation window (month 27 before interview); the share who are literate (secondary or higher education, or able to read all or part of a sentence); and the share in the poorest two wealth quintiles. Each is grouped into thirds at cut points pooled across surveys, with the two surveys given equal weight, so that a category has the same meaning in both. The cut points are 11.8% and 25.0% for modern use, 36.0% and 62.5% for literacy, and 7.9% and 45.5% for poverty.

### Statistical analysis

Trajectories are described by a sequence plot of individual calendar histories, drawn with probability proportional to sampling weight from women whose state changed at least once, and the weighted percentage of women in each state by month [40]; a Sankey diagram of states 27, 15 and 3 months before interview; and a chord diagram of monthly movements per 1,000 woman-months. They are produced with `ggplot2` [46], `ggalluvial` [47] and `circlize` [48].

Monthly transition probabilities among modern use, non-use and pregnancy form a discrete-time multistate model [38, 39]. Each is the weighted number of woman-months moving from one state to another divided by the weighted number beginning in the origin state. Exits from modern use are classified as stopping to become pregnant, stopping with reduced need (infrequent sex, menopause or end of union) and stopping while still in need (all other reasons, including none recorded). Implied long-run use is the steady-state share of the chain in modern use; switching is the monthly probability of changing between modern methods among months of use. The difference in implied long-run modern use between surveys is attributed to seven groups of transitions by a Shapley decomposition [41]. Because this index assumes the next state depends only on the current one, we report it with observed use, by age group and by duration of use, and as distance from the steady state (a 24-month projection from month 27 and the time to halve the gap). Resumption is the cumulative incidence of any modern method in the first 12 months after stopping, with pregnancy as a competing event [39], in spells beginning 3–62 months before interview, by reason for stopping.

The differences between surveys in the monthly probability of stopping (groups: methods), uptake after birth (groups: places of delivery), the urban share of women (groups: regions), and modern use among married women are divided into two parts by a Kitagawa decomposition [44]. For a rate *R*_*s*_ = ∑_*k*_ *w*_*sk*_ *r*_*sk*_ in survey *s*, with *w*_*sk*_ the share of group *k* and *r*_*sk*_ its rate,

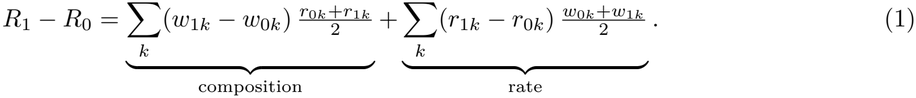

The parts add up exactly and do not depend on the reference survey. Modern use among married women is the product of demand *D*_*s*_ and the share met by modern methods *G*_*s*_, so it divides instead into a demand part, (*D*_1_ − *D*_0_)(*G*_0_ + *G*_1_)*/*2, and a coverage part, (*G*_1_ − *G*_0_)(*D*_0_ + *D*_1_)*/*2.

Four monthly flows (stopping while in need, stopping to become pregnant, uptake by non-users, and uptake during or right after pregnancy) are decomposed with weighted linear probability models fitted by survey *s* (0 for 2016, 1 for 2024–25), *Y*_*it*_ = *α*_*s*_ + ∑_*k*_ *β*_*sk*_*x*_*itk*_ + *ε*_*it*_, where *x*_*itk*_ are covariate indicators and the wealth score. With 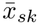 and 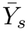 the weighted means, the difference divides exactly into composition *E* and coefficient *C* parts [42, 43],

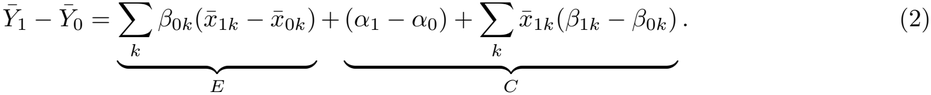

Coefficients of categorical variables are expressed as deviations from their mean, and wealth is centred at the survey mean [49]. The reference is the 2016 coefficients; we also report the 2024–25 coefficients and the average of the two. A linear model is used because the outcomes are rare and nonlinear allocation can be unstable [50]; weighted logistic models check the aggregate parts [51, 52] and give adjusted odds ratios. The extended and full models add six or all fifteen further factors to the covariates, for the four flows and uptake after birth; the flows are also estimated by third of each area variable.

Uptake after birth is analysed among live births 4–27 months before interview to mothers aged 15–46, linked to the calendar by month of birth. The outcomes are use of a modern method in the month after the birth, starting one within six or 12 months, and the cumulative incidence of starting in months 1–12 with a new pregnancy as a competing event. Place of delivery (home or other, public health facility, government hospital, private or non-governmental facility) and caesarean section are added to the covariates when uptake is decomposed.

The flows and uptake after birth are repeated by residence at interview, and for all women with 2024–25 weights adjusted so that the urban share within each region equals its 2016 share. All estimates use women’s sampling weights. Intervals are 95% percentiles of 1,000 replicates of a rescaling bootstrap that resamples enumeration areas within strata [53], independently by survey, with fixed seeds; the same replicates serve every estimate. *A leakier bucket* was defined a priori as an increase in stopping while in need, or a decrease in switching or resumption, with a 95% interval excluding zero and a fall in the point estimate of implied use. The criteria are applied to months 3–26 and 27–50 before interview, and changes between windows use the same replicates. Sensitivity analyses vary the window, the sample, the classification of exits (including treating exits with no recorded reason as stopping to become pregnant or as reduced need) and the covariates and reference coefficients of the decompositions. Analyses use R version 4.6.2 [54].

### Ethical considerations

This study is a secondary analysis of de-identified data from The DHS Program, which are available to registered users (22 June 2026). Ethical approval for the original surveys was obtained by the implementing institutions and ICF, and interviews were conducted after informed consent [1, 4]. During the preparation of this manuscript, the author used Google Gemini to assist with text editing, R script refinement and LATEX formatting, and Consensus.app for literature discovery. The author reviewed and edited the content and takes full responsibility for it.

## Results

### Samples and context

The 2016 and 2024–25 files contained 15,683 and 21,395 women from 643 and 797 enumeration areas, and contributed 347,925 and 471,403 woman-months to the main windows (Table 1). The composition of women changed between surveys. The share never in union rose from 25.7% to 29.5%, the urban share from 22.2% to 34.6% and the share literate from 42.3% to 57.5%. The share with no education fell from 47.8% to 32.5%, and the share with five or more births from 27.9% to 21.5%. Area modern use changed little, a mean of 19.6% and 19.0% among other women in the area.

**Table 1.** Characteristics of women and size of the analytic samples.

| Characteristic | 2016 | 2024–25 |
|---|---|---|
| Women interviewed (unweighted) | 15,683 | 21,395 |
| Enumeration areas | 643 | 797 |
| Woman-months analysed (unweighted) | 347,925 | 471,403 |
| *Age (years)* |  |  |
| 15–19 | 21.6 | 22.8 |
| 20–24 | 17.6 | 16.6 |
| 25–29 | 18.9 | 18.1 |
| 30–34 | 15.0 | 13.0 |
| 35–39 | 12.3 | 13.2 |
| 40–49 | 14.7 | 16.3 |
| *Marital status* |  |  |
| Never in union | 25.7 | 29.5 |
| Currently in union | 65.2 | 61.3 |
| Formerly in union | 9.1 | 9.2 |
| *Children ever born* |  |  |
| No birth | 32.5 | 34.9 |
| 1–2 births | 21.8 | 25.7 |
| 3–4 births | 17.8 | 17.9 |
| 5 or more | 27.9 | 21.5 |
| *Literacy* |  |  |
| Literate | 42.3 | 57.5 |
| *Residence* |  |  |
| Urban | 22.2 | 34.6 |
| Rural | 77.8 | 65.4 |
| *Education* |  |  |
| None | 47.8 | 32.5 |
| Primary | 35.0 | 39.3 |
| Secondary | 11.6 | 19.1 |
| Higher | 5.6 | 9.2 |
| *Wealth quintile* |  |  |
| Poorest | 16.8 | 16.1 |
| Poorer | 17.9 | 17.4 |
| Middle | 19.0 | 18.9 |
| Richer | 19.8 | 21.6 |
| Richest | 26.5 | 26.1 |
| Characteristic | 2016 | 2024–25 |
| *Region* |  |  |
| Tigray | 7.2 | 5.7 |
| Afar | 0.8 | 0.9 |
| Amhara | 23.7 | 24.2 |
| Oromia | 36.4 | 38.2 |
| Somali | 2.9 | 3.0 |
| Benishangul-Gumuz | 1.0 | 1.0 |
| SNNPR and successor regions | 21.0 | 19.0 |
| Gambela | 0.3 | 0.4 |
| Harari | 0.2 | 0.3 |
| Addis Ababa | 5.9 | 6.7 |
| Dire Dawa | 0.6 | 0.5 |
| *Area modern use* |  |  |
| Mean share in the area | 19.6 | 19.0 |
| Low third | 34.7 | 32.5 |
| Middle third | 29.9 | 36.5 |
| High third | 35.4 | 30.9 |
| *Area women’s literacy* |  |  |
| Mean share in the area | 42.3 | 57.5 |
| Low third | 48.1 | 18.6 |
| Middle third | 30.5 | 36.2 |
| High third | 21.4 | 45.2 |
| *Area poverty* |  |  |
| Mean share in the area | 34.7 | 33.4 |
| Low third | 27.1 | 39.6 |
| Middle third | 39.9 | 26.9 |
| High third | 32.9 | 33.6 |
| Modern method at interview, all women | 24.9 | 22.7 |
| Modern method at interview, married women | 35.3 | 34.5 |
| *Modern use in the analysis window, ages 15–46 (%)* |  |  |
| All women, observed (mean of months 3–26 before interview) | 20.8 | 20.0 |
| All women, implied long-run use | 26.9 | 24.8 |
| Married women, observed (mean of months 3–26 before interview) | 27.9 | 28.8 |
| Married women, implied long-run use | 35.4 | 34.8 |
| *Currently married women: fertility preference (%)* |  |  |
| Wants a child within 2 years | 17.5 | 27.5 |
| Wants a child later | 35.7 | 38.3 |
| Wants no more, or sterilised | 36.7 | 19.3 |
| Total demand for family planning | 58.2 | 50.9 |
| Unmet need | 22.3 | 15.4 |

Values are weighted percentages unless stated otherwise. Age and the other characteristics are for all women interviewed, who were aged 15–49 at interview; the monthly analyses cover the months in which a woman was aged 15–46, so the oldest women contribute only their earlier months. Area variables are shares among the other women of the enumeration area, with areas divided into thirds. Fertility preference, demand and unmet need are for currently married women.

Modern use at interview among all women aged 15–49 was 24.9% in 2016 and 22.7% in 2024–25, and among currently married women 35.3% and 34.5%. Currently married women were 65.2% and 61.3% of all women interviewed, the rest being women never or formerly in union. In the analysis window, months 3–26 before interview, ages 15–46, observed use averaged 20.8% and 20.0% among all women and 27.9% and 28.8% among married women, and the long-run use implied by the monthly probabilities was 26.9% and 24.8% among all women and 35.4% and 34.8% among married women (Table 1).

Our life-table estimates of 12-month discontinuation for all methods were 35.2% and 39.8%. Between surveys, demand among married women fell by 7.3 points (95% CI 4.5 to 9.9) and the share of demand met by modern methods rose by 7.1 points (3.5 to 11.3). In the accounting of these two changes, lower demand corresponded to −4.7 points of modern use and higher coverage to +3.9 points. The share of married women wanting a child within two years rose from 17.5% to 27.5%, and the share wanting no more children, including sterilised women, fell from 36.7% to 19.3% (Table 1; S1 Table).

### Trajectories and movements between methods

In both surveys the weighted share of women using a modern method rose within the 24-month window, from 19.8% to 25.5% in 2016 and from 19.6% to 24.6% in 2024–25 (S2 Fig). Three months before interview, injectables accounted for 16.3% of women in 2016 and 13.7% in 2024–25, and implants for 6.1% and 7.7%. The three-point view shows that 44% of women in 2016 and 49% in 2024–25 were not using at 27, 15 and 3 months before interview (S3 Fig). Women using injectables at both 27 and 3 months fell from 7.2% to 6.1% of all women, and those using implants at both points rose from 2.4% to 3.5%. Movement from non-use to injectables between these two points fell from 6.3% to 4.8%, and movement from pregnancy to implants rose from 0.7% to 1.3%. Month-to-month movements that involved a method numbered 14.0 per 1,000 woman-months in 2016 and 15.0 in 2024–25 (Fig 3). Starts of injectables from non-use fell from 4.7 to 4.0, while movements from implants to non-use rose from 0.6 to 1.0. Starts from pregnancy rose for injectables, from 0.55 to 0.78, and for implants, from 0.11 to 0.40.

**Fig 3.**
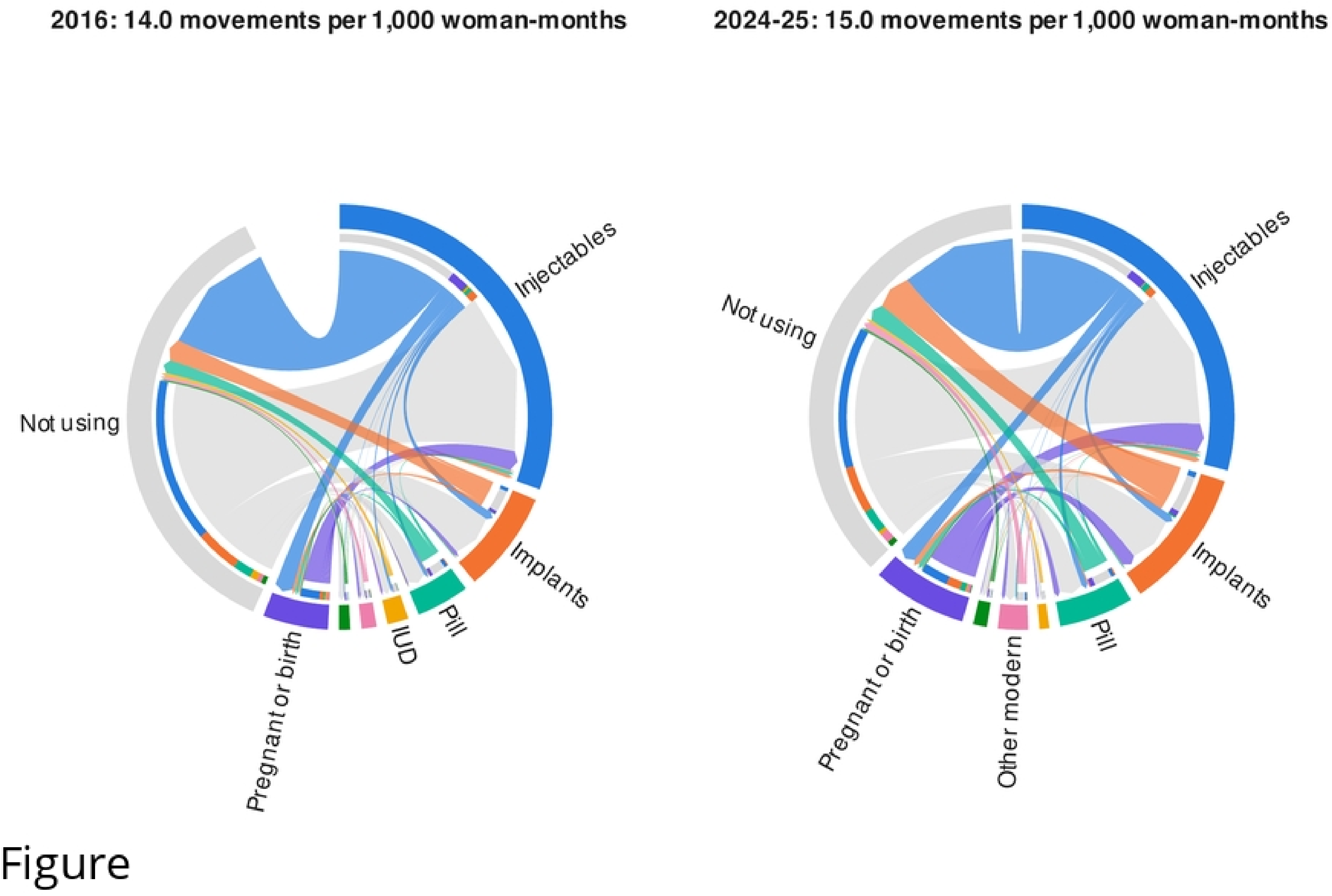
Chord diagram of monthly movements involving a contraceptive method, per 1,000 woman-months. Both circles use the same scale. Movements between non-use and pregnancy that involve no method are omitted, as are movements between two methods in the same group (for example between two “other modern” methods, or between two traditional methods).

### Monthly flows and their contribution to the plateau

Observed modern use among all women aged 15–46 did not differ clearly between the windows (difference −0.8, 95% CI −2.7 to 1.3), and neither did the long-run use implied by the monthly probabilities (26.9% and 24.8%; difference −2.1, −5.1 to 1.0) (Table 2; Fig 4). Among married women alone, observed use in the window changed by 0.9 points (−1.8 to 3.8) and implied use by −0.6 (−4.4 to 3.3); uptake by non-users contributed −0.2 (−2.7 to 2.2), while uptake after pregnancy (2.7; 1.7 to 3.6) and stopping to become pregnant (−1.8; −3.5 to −0.1) were as in the main analysis. Part of the weaker entry by non-users among all women therefore reflects the larger share of women never in union.

**Fig 4.**
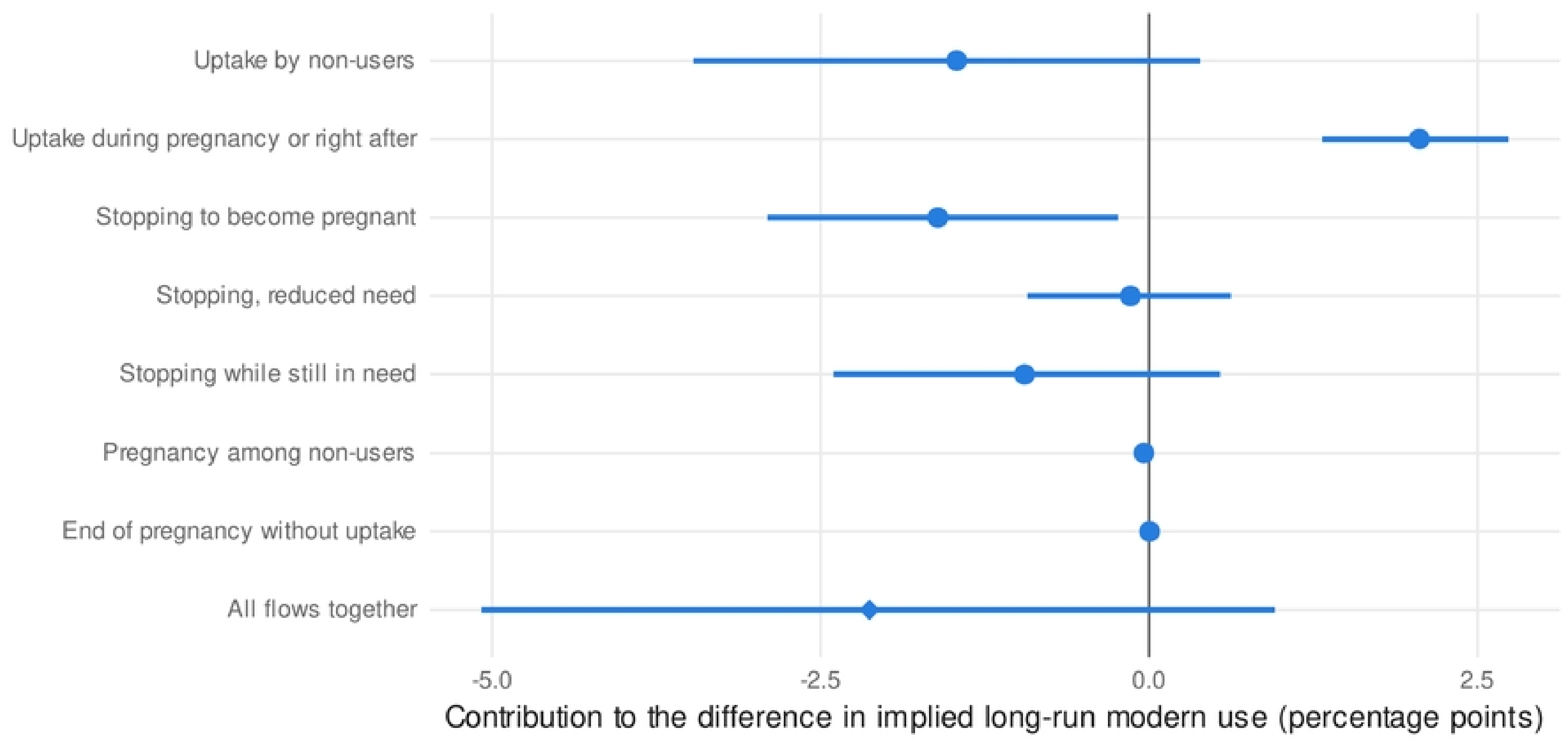
Contribution of each flow to the difference in implied long-run modern use, 2024–25 compared with 2016 (Shapley allocation), with 95% bootstrap intervals.

**Table 2.** Monthly flow probabilities and their contributions to the difference in implied long-run modern use, with 95% bootstrap intervals.

| Flow | 2016 | 2024–25 | Difference (95% CI) | Contribution (95% CI) |
|---|---|---|---|---|
| *Monthly probability (%), given the state of origin* |  |  |  |  |
| Uptake by non-users | 1.01 | 0.92 | −0.09 (−0.20, 0.02) | −1.46 (−3.47, 0.39) |
| Uptake during pregnancy or right after | 0.70 | 1.45 | 0.75 (0.48, 1.01) | 2.06 (1.32, 2.74) |
| Stopping to become pregnant | 1.20 | 1.43 | 0.23 (0.03, 0.42) | −1.61 (−2.90, −0.23) |
| Stopping, reduced need | 0.33 | 0.35 | 0.02 (−0.09, 0.14) | −0.14 (−0.93, 0.62) |
| Stopping while still in need | 1.09 | 1.23 | 0.14 (−0.08, 0.36) | −0.95 (−2.40, 0.54) |
| Pregnancy among non-users | 1.90 | 1.58 | −0.32 (−0.47, −0.17) | −0.04 (−0.10, 0.02) |
| End of pregnancy without uptake | 10.59 | 10.20 | −0.39 (−0.76, 0.00) | 0.01 (0.00, 0.02) |
| All flows together |  |  |  | −2.13 (−5.08, 0.96) |
| *Level and accounting (per 100 women or woman-months)* |  |  |  |  |
| Observed mean modern use | 20.8 | 20.0 | −0.8 (−2.7, 1.3) |  |
| Implied long-run modern use | 26.9 | 24.8 | −2.1 (−5.1, 1.0) |  |
| Monthly inflow to use | 0.76 | 0.79 | 0.03 (−0.05, 0.11) |  |
| Monthly outflow from use | 0.54 | 0.60 | 0.06 (−0.01, 0.12) |  |
| Switching between methods (per 100 months of use) | 0.36 | 0.43 | 0.08 (−0.02, 0.19) |  |
| Stopping for any reason (% of users) | 2.61 | 3.01 | 0.39 (0.07, 0.73) |  |
| Pregnancy ends followed at once by a method (%) | 6.2 | 12.4 | 6.2 (4.0, 8.4) |  |

Implied use was above observed use by 6.1 points (4.6 to 7.6) in 2016 and 4.8 (3.7 to 5.8) in 2024–25 among all women, and by 7.5 (5.7 to 9.4) and 6.0 (4.6 to 7.4) among married women. The gap arises because the observed distribution of women was not at the steady state of its own monthly rates. Observed use rose within each window, from 19.6% in month 27 to 23.2% in month 3 in 2016 and from 19.1% to 22.2% in 2024–25, in part because women age within the window (S2 Fig), and the chain approaches its steady state slowly: the distance to it halves in about 19 months (95% CI 18 to 20) and 17 (16 to 18), so the 24-month window closes only part of the gap. Starting the chain from the observed distribution in month 27 and applying the window’s monthly probabilities for 24 months gave 23.9% (22.2 to 25.5) and 22.6% (21.3 to 24.1) in month 3, within 0.7 and 0.4 points of observed use (among married women it fell 1.2 and 1.5 points short), so the monthly rates reproduce the rise that was seen. The window mean of observed use is lower than the month-3 level because it includes the earlier months. The gap did not differ clearly between surveys (−1.3; −3.0 to 0.6) and persisted after age standardisation (5.7 and 4.3 points; S12 Table).

Uptake during pregnancy or right after it doubled, from 0.70% to 1.45% of such months, and the share of pregnancy ends followed at once by a method rose from 6.2% to 12.4%. This change added 2.1 points (1.3 to 2.7) to implied use. Stopping to become pregnant rose from 1.20% to 1.43% of months of use and subtracted 1.6 points (0.2 to 2.9). Uptake by non-users was slightly lower (1.01% and 0.92%) and stopping while still in need slightly higher (1.09% and 1.23%). The intervals for both changes and both contributions included zero. Pregnancy among non-users fell from 1.90% to 1.58% of months, which had almost no effect on implied use. Stopping for any reason rose from 2.61% to 3.01% (difference 0.39, 0.07 to 0.73), and switching between modern methods did not change clearly.

### Rural and urban women

The urban share of women interviewed rose from 22.2% to 34.6% (12.5 points; 9.7 to 15.0). Only 0.6 points (−0.2 to 1.4) came from a change in the regional distribution of women and 11.9 (9.3 to 14.5) from a rise of the urban share within regions, largest in Benishangul-Gumuz (28.6 points), Somali (24.5), the southern regions (15.7), Tigray (13.3) and Oromia (12.9), and absent in Addis Ababa, Harari and Dire Dawa (S11 Table). The similar national level concealed different movements among rural and urban women (Table 3). Among rural women, observed use fell from 20.0% to 18.3% (−1.8 points; −4.1 to 0.5) and implied use from 27.5% to 22.5% (−5.0; −8.6 to −1.4), with contributions of −3.2 (−5.6 to −0.9) from uptake by non-users, −2.2 (−3.8 to −0.7) from stopping to become pregnant and 1.4 (0.7 to 2.1) from uptake right after pregnancy. Among urban women, observed use was 23.7% and 23.2%, and implied use rose from 25.6% to 28.8% (3.2; −1.3 to 8.0), with 2.3 (−0.6 to 5.3) from uptake by non-users, 1.4 (0.1 to 2.8) from uptake right after pregnancy and −0.1 (−2.4 to 2.1) from stopping to become pregnant. Stopping while in need did not change clearly in either group (rural 0.13 per 100 user-months, −0.12 to 0.39; urban 0.20, −0.15 to 0.57).

**Table 3.** Observed and implied long-run modern use, change between surveys and contribution of each flow, for all women, urban women, rural women, and all women with the 2024–25 weights changed so that the urban share within each region equals its 2016 value (95% bootstrap intervals).

| Measure | All women (main) | Urban women | Rural women | Urban share fixed at 2016 |
|---|---|---|---|---|
| Observed use, 2016 and 2024–25 (%) | 20.8 and 20.0 | 23.7 and 23.2 | 20.0 and 18.3 | 20.8 and 19.3 |
| Implied long-run use, 2016 and 2024–25 (%) | 26.9 and 24.8 | 25.6 and 28.8 | 27.5 and 22.5 | 26.9 and 23.8 |
| *Change between surveys (percentage points; stopping while in need as monthly probability)* |  |  |  |  |
| Change in observed use | −0.8 (−2.7, 1.3) | −0.4 (−3.7, 3.0) | −1.8 (−4.1, 0.5) | −1.6 (−3.4, 0.5) |
| Change in implied long-run use | −2.1 (−5.1, 1.0) | 3.2 (−1.3, 8.0) | −5.0 (−8.6, −1.4) | −3.1 (−6.1, −0.1) |
| Change in stopping while in need (monthly probability) | 0.14 (−0.08, 0.36) | 0.20 (−0.15, 0.57) | 0.13 (−0.12, 0.39) | 0.13 (−0.08, 0.34) |
| *Contribution of each flow to the change in implied use (percentage points)* |  |  |  |  |
| Uptake by non-users | −1.5 (−3.5, 0.4) | 2.3 (−0.6, 5.3) | −3.2 (−5.6, −0.9) | −2.1 (−4.2, −0.2) |
| Uptake right after pregnancy | 2.1 (1.3, 2.7) | 1.4 (0.1, 2.8) | 1.4 (0.7, 2.1) | 1.7 (1.1, 2.3) |
| Stopping to become pregnant | −1.6 (−2.9, −0.2) | −0.1 (−2.4, 2.1) | −2.2 (−3.8, −0.7) | −1.6 (−2.9, −0.3) |
| Stopping while in need | −0.9 (−2.4, 0.5) | −1.3 (−4.1, 1.0) | −0.9 (−2.6, 0.8) | −0.9 (−2.3, 0.5) |
| All flows together | −2.1 (−5.1, 1.0) | 3.2 (−1.3, 8.0) | −5.0 (−8.6, −1.4) | −3.1 (−6.1, −0.1) |

Residence is at interview. The weight factors were calculated once from the real data, so their uncertainty is not part of the intervals.

With the urban share of women held at its 2016 value within regions, observed use fell from 20.8% to 19.3% (−1.6; −3.4 to 0.5) and implied use from 26.9% to 23.8% (−3.1; −6.1 to −0.1); uptake right after pregnancy contributed 1.7 (1.1 to 2.3), stopping to become pregnant −1.6 (−2.9 to −0.3), uptake by non-users −2.1 (−4.2 to −0.2) and stopping while in need −0.9 (−2.3 to 0.5). The national plateau therefore partly reflects the rise in the urban share, which offset weaker entry by rural non-users and more stopping to become pregnant among rural women. Observed rural use itself did not change clearly, so the evidence for lower rural use rests more on the monthly flows than on prevalence.

### Resumption after stopping and method mix

Among women who stopped while still in need (1,142 spells in 2016 and 1,905 in 2024–25), the cumulative percentage resuming a modern method within 12 months rose from 21.1% to 34.2% (difference 13.2, 6.0 to 21.0) (Table 4; Fig 5). The difference was already present by three months (12.9% and 21.3%). Even in 2024–25, about two thirds had not resumed a modern method within a year. Resumption after stopping to become pregnant was low but rose from 2.0% to 6.7%. Resumption after stopping for reduced need did not change clearly.

**Fig 5.**
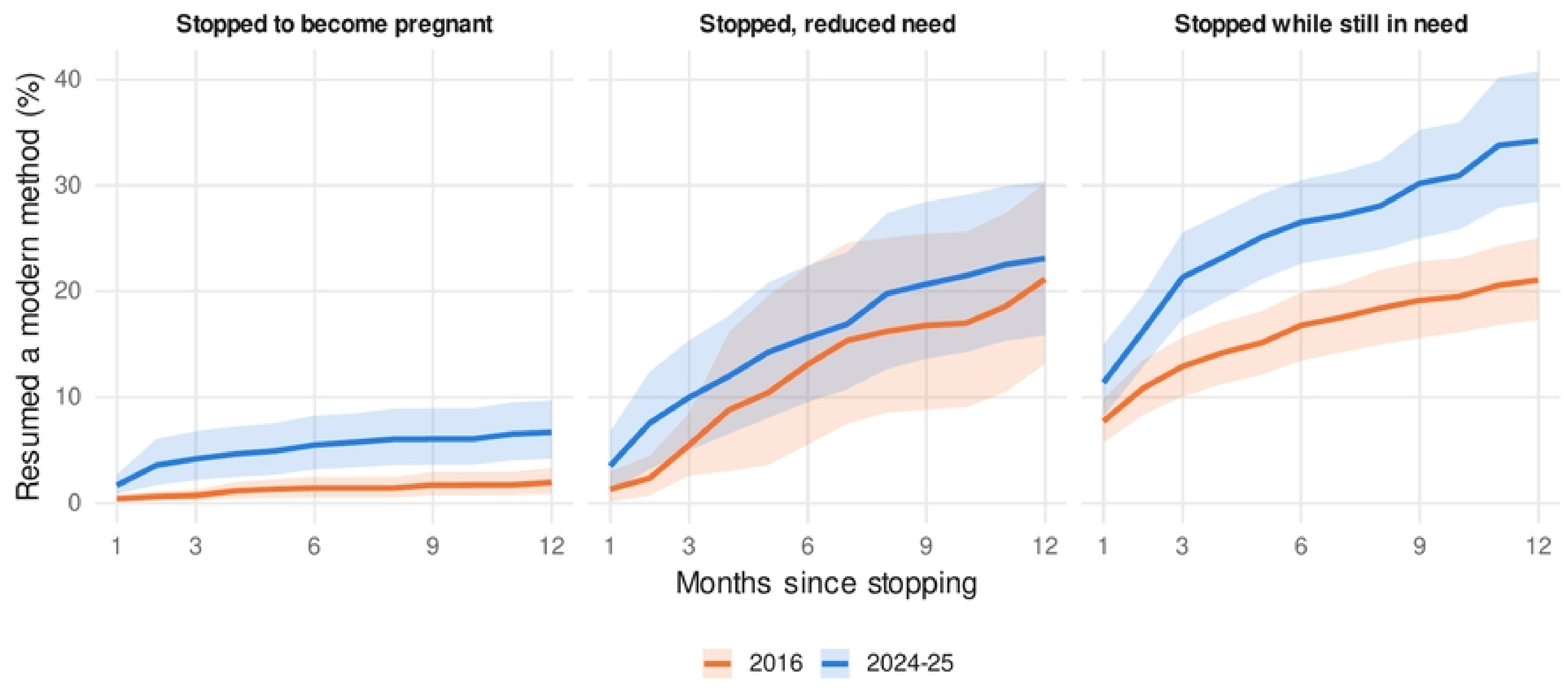
Cumulative percentage resuming a modern method after stopping, by reason, with pregnancy as a competing event. Bands are 95% bootstrap intervals.

**Table 4.**
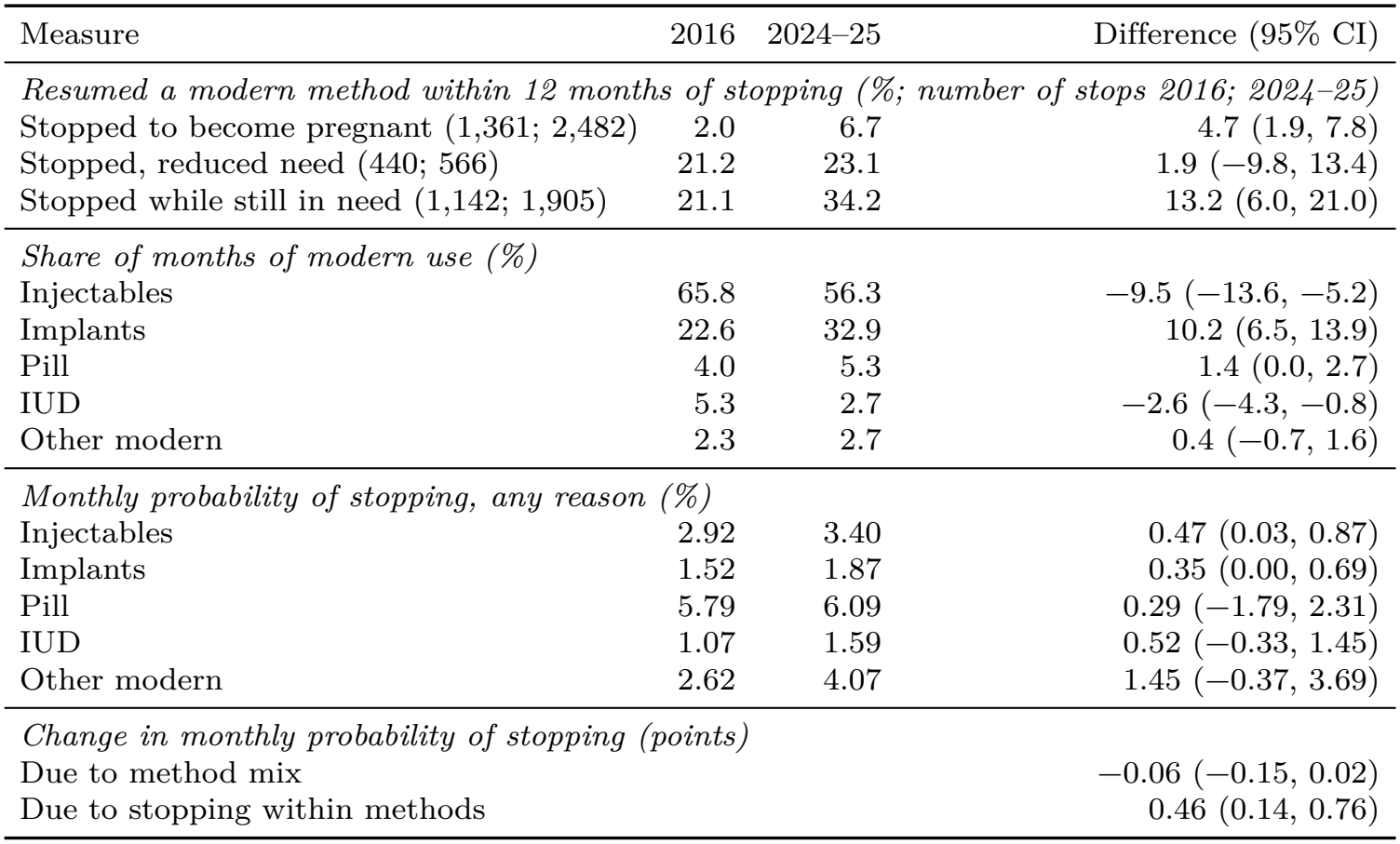
Resumption of modern contraception after stopping, by reason, and method mix and stopping, with 95% bootstrap intervals.

| Measure | 2016 | 2024–25 | Difference (95% CI) |
|---|---|---|---|
| *Resumed a modern method within 12 months of stopping (%; number of stops 2016; 2024–25)* |  |  |  |
| Stopped to become pregnant (1,361; 2,482) | 2.0 | 6.7 | 4.7 (1.9, 7.8) |
| Stopped, reduced need (440; 566) | 21.2 | 23.1 | 1.9 (−9.8, 13.4) |
| Stopped while still in need (1,142; 1,905) | 21.1 | 34.2 | 13.2 (6.0, 21.0) |
| *Share of months of modern use (%)* |  |  |  |
| Injectables | 65.8 | 56.3 | −9.5 (−13.6, −5.2) |
| Implants | 22.6 | 32.9 | 10.2 (6.5, 13.9) |
| Pill | 4.0 | 5.3 | 1.4 (0.0, 2.7) |
| IUD | 5.3 | 2.7 | −2.6 (−4.3, −0.8) |
| Other modern | 2.3 | 2.7 | 0.4 (−0.7, 1.6) |
| *Monthly probability of stopping, any reason (%)* |  |  |  |
| Injectables | 2.92 | 3.40 | 0.47 (0.03, 0.87) |
| Implants | 1.52 | 1.87 | 0.35 (0.00, 0.69) |
| Pill | 5.79 | 6.09 | 0.29 (−1.79, 2.31) |
| IUD | 1.07 | 1.59 | 0.52 (−0.33, 1.45) |
| Other modern | 2.62 | 4.07 | 1.45 (−0.37, 3.69) |
| *Change in monthly probability of stopping (points)* |  |  |  |
| Due to method mix |  |  | −0.06 (−0.15, 0.02) |
| Due to stopping within methods |  |  | 0.46 (0.14, 0.76) |

The share of use contributed by injectables fell from 65.8% to 56.3% and that of implants rose from 22.6% to 32.9%. The monthly probability of stopping rose for injectables, from 2.92% to 3.40%, and for implants, from 1.52% to 1.87%, although the lower bound of the interval for the implant difference was close to zero. The overall rise in stopping came from changes within methods (0.46 points, 0.14 to 0.76) and not from the change in method mix (−0.06, −0.15 to 0.02) (Table 4).

### Differences between areas

Flows differed with the contraceptive use, literacy and poverty of the enumeration area (S4 Fig; S2 Table). In the low, middle and high thirds of areas by modern use, uptake by non-users was 0.61%, 1.12% and 1.39% a month in 2016 and 0.58%, 0.96% and 1.31% in 2024–25, and stopping while still in need was higher in low-use than in high-use areas (1.70% and 0.83% in 2016; 1.76% and 1.06% in 2024–25). These associations remained after adjustment for individual characteristics, region and the other area variables (S4 Table): comparing the high with the low third of area use in 2024–25, the adjusted odds ratios were 1.98 (1.58 to 2.52) for uptake by non-users and 0.65 (0.47 to 0.90) for stopping while in need. The proportion of women living in low-literacy areas fell from 48.1% to 18.6%, so the areas in this group in 2024–25 are a more selected set than in 2016, and changes within thirds of area literacy should not be read as changes in the same places.

### Multivariable decomposition

Of the 0.14-point difference in stopping while still in need, 0.02 was attributed to composition and 0.12 to coefficients, and none of the totals or variable blocks was clearly different from zero (Table 5; S15 Table). Stopping to become pregnant rose by 0.23 points, of which composition accounted for −0.08 (−0.27 to 0.12) and coefficients for 0.32 (0.08 to 0.54). The education coefficients had a negative component (−0.17, −0.31 to −0.03).

**Table 5.** Decomposition of the change in four monthly flows between surveys into a composition part and a coefficient part, with the 2016 coefficients as the reference (percentage points, 95% bootstrap intervals).

|  | Monthly probability (%) |  | Total change | Composition | Coefficients |
| Flow | 2016 | 2024–25 | (points) | (points) | (points) |
|---|---|---|---|---|---|
| Uptake by non-users | 1.01 | 0.92 | −0.09 (−0.20, 0.02) | −0.10 (−0.20, 0.00) | 0.01 (−0.12, 0.15) |
| Uptake during pregnancy or right after | 0.70 | 1.45 | 0.75 (0.48, 1.01) | 0.23 (−0.04, 0.51) | 0.51 (0.13, 0.87) |
| Stopping to become pregnant | 1.20 | 1.43 | 0.23 (0.03, 0.42) | −0.08 (−0.27, 0.12) | 0.32 (0.08, 0.54) |
| Stopping while still in need | 1.09 | 1.23 | 0.14 (−0.08, 0.36) | 0.02 (−0.16, 0.21) | 0.12 (−0.17, 0.38) |

Composition is the part due to differences in the distribution of age, parity, union status, residence, education, wealth, region and the three area variables; coefficients are the part due to differences in the associations, including the constant. Variable-level contributions are in S15 Table and S16 Table.

Uptake by non-users differed by −0.09 points. Composition accounted for −0.10 (−0.20 to 0.00) and coefficients for 0.01 (−0.12 to 0.15) (Table 5; S16 Table). Union status (−0.06, −0.09 to −0.03), age (−0.05, −0.08 to −0.02) and parity (−0.04, −0.07 to −0.01) lowered the composition part, and education raised it (0.05, 0.02 to 0.09). The composition part from the logistic model was smaller and not clear (−0.06, −0.16 to 0.07). Of the 0.75-point rise in uptake during pregnancy or right after, composition accounted for 0.23 (−0.04 to 0.51) and coefficients for 0.51 (0.13 to 0.87). Age coefficients contributed to the latter (0.14, 0.02 to 0.27), mostly through ages 25–34 (S3 Table). The aggregate parts from logistic models were close to the linear decomposition for this flow (S5 Table; S1 Fig). The split for uptake by non-users depended on which survey’s coefficients were the reference: composition was −0.10 with the 2016 coefficients, 0.03 (−0.08 to 0.11) with the 2024–25 coefficients and −0.04 (−0.12 to 0.04) with the average of the two. For uptake right after pregnancy, coefficients carried the larger part under all three (composition 0.23, 0.14 and 0.19; S8 Table). We therefore regard the decomposition of uptake by non-users as inconclusive.

Fifteen further individual factors changed greatly between surveys, most of all phone ownership (27.3% to 48.9%) and health insurance (5.3% to 45.7%; S9 Table), but none contributed more than 0.12 points to the composition part of any monthly flow, and with all fifteen the coefficient parts for stopping while in need, stopping to become pregnant and uptake by non-users stayed at 0.14 (−0.25 to 0.49), 0.33 (0.02 to 0.59) and 0.01 (−0.19 to 0.22) (S18 Table). For uptake right after pregnancy the composition part rose to 0.44 (0.05 to 0.86) with the 2016 coefficients as the reference, but the shift was not stable (composition −0.01 with the 2024–25 coefficients and 0.21 with the average of the two). Because most of these factors are measured at interview and may follow from contraceptive use, they are a check on the main decomposition and not explanations of it.

### Uptake after a live birth and delivery care

We analysed 4,236 deliveries with a live birth in 2016 and 5,170 in 2024–25. The percentage delivered in a health facility rose from 34.5% to 61.1%, with increases in health centres and other public facilities (24.7% to 36.5%) and government hospitals (8.3% to 21.9%) (Table 6). Use of a modern method in the month after birth rose from 5.6% to 12.0% (difference 6.4 points, 4.1 to 8.6). Starting a method within six months rose from 22.4% to 33.6% (11.2, 7.0 to 16.0), and within 12 months from 28.3% to 40.3% (12.0, 7.3 to 17.1).

**Table 6.**
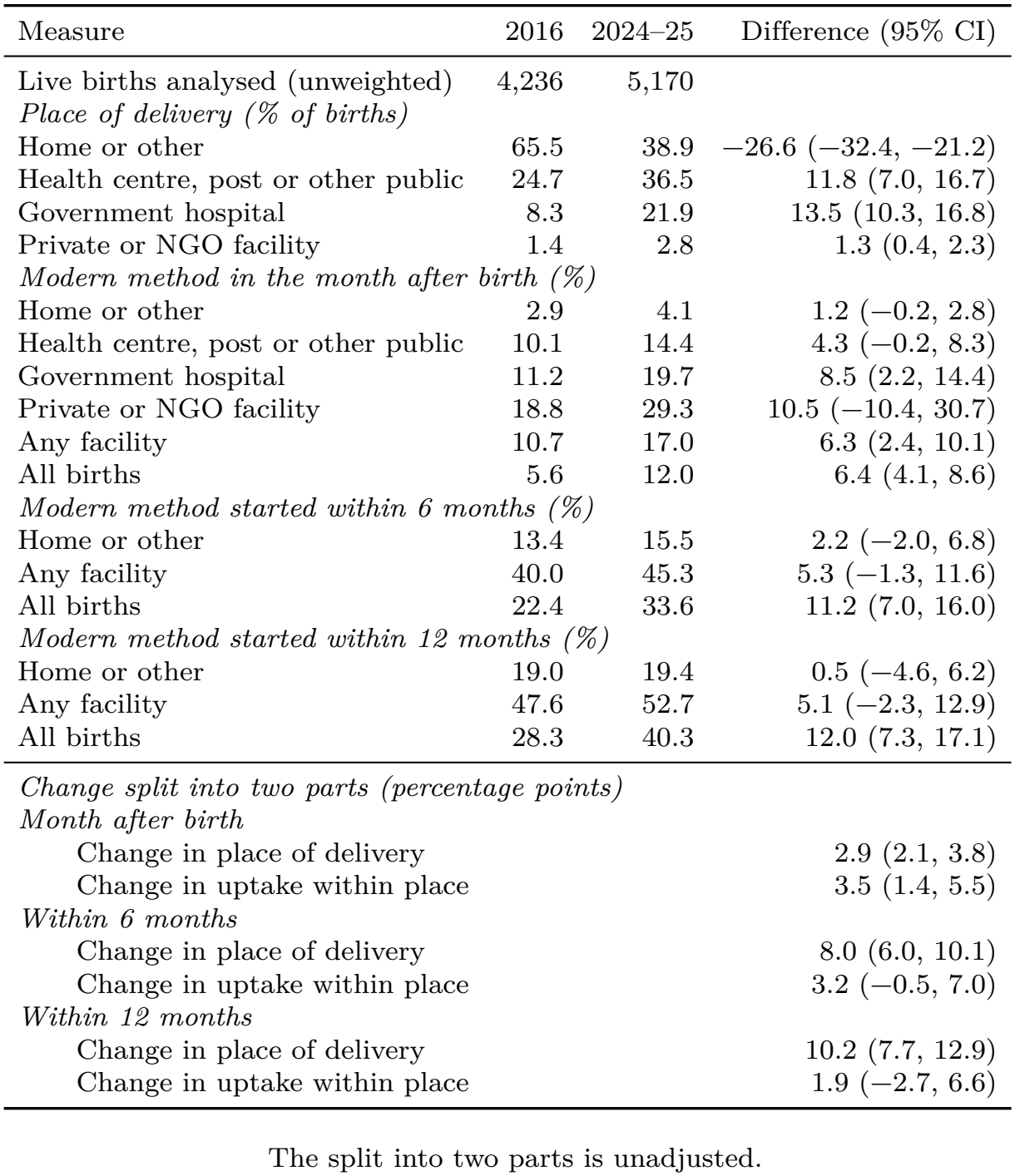
Place of delivery and uptake of a modern method after a live birth, with 95% bootstrap intervals.

The change in place of delivery matched 2.9 points (2.1 to 3.8) of the rise in the month after birth, and changes within places 3.5 points (1.4 to 5.5). Over longer periods the shift in place dominated: 8.0 points (6.0 to 10.1) at six months and 10.2 points (7.7 to 12.9) at 12 months, against 3.2 (−0.5 to 7.0) and 1.9 (−2.7 to 6.6) within places. After home births, the percentage starting within 12 months was 19.0% in 2016 and 19.4% in 2024–25, compared with 47.6% and 52.7% after facility births. The cumulative incidence curves, which treat a new pregnancy as a competing event, show the same pattern (Fig 6).

**Fig 6.**
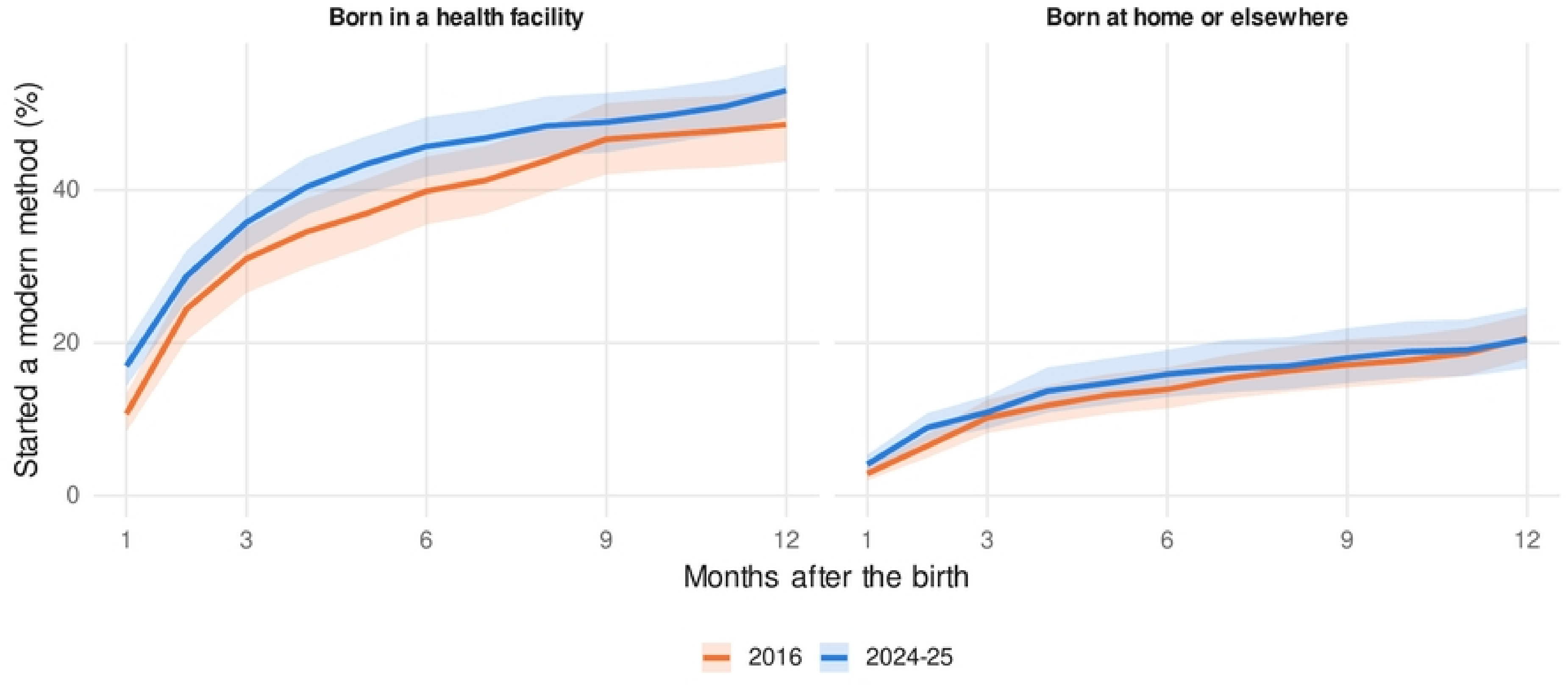
Cumulative percentage starting a modern method after a live birth, by place of delivery, with a new pregnancy as a competing event. Bands are 95% bootstrap intervals.

In the adjusted decomposition of use in the month after birth, composition accounted for 2.5 points (0.3 to 4.9), including 1.1 (0.1 to 2.1) from place of delivery, and coefficients for 3.9 (0.7 to 6.8) (S17 Table). For starting within six months, composition accounted for 7.8 points (2.3 to 12.6), including 3.1 (1.1 to 5.5) from place of delivery and 3.2 (0.8 to 5.4) from education, and the coefficient part was not clear (3.4, −1.7 to 9.0). Adjusted contributions of place were therefore well below the unadjusted ones, because women delivering in facilities also differ in other characteristics. Adding antenatal visits changed little. The composition part for the month after birth was not clear without the delivery variables or among mothers resident for at least three years (S7 Table).

The gain after birth did not depend on the urban share (S21 Table). Facility delivery rose from 27.0% to 49.5% among rural mothers (22.5 points; 16.2 to 28.9) and was unchanged among urban mothers (88.8% and 88.3%). Among rural mothers, a modern method in the month after birth rose from 4.6% to 8.4% (3.9; 1.8 to 5.7), a method within six months from 18.8% to 26.4% (7.6; 3.2 to 12.3) and within 12 months from 25.0% to 33.1 % (8.1; 2.7 to 13.6), of which the change in place of delivery matched 1.7, 5.6 and 8.1 points. Among urban mothers, use in the month after birth rose from 12.9% to 20.2% (7.2; 0.2 to 14.0), all of it within places, and the changes at six and 12 months were not clear. With the urban share held at its 2016 value, facility delivery rose from 34.5% to 56.6% (22.1; 16.4 to 28.0) and a method within six months from 22.4% to 31.0% (8.5; 4.5 to 13.0), of which 6.6 points (4.7 to 8.7) matched the change in place.

### Leaky-bucket criteria and sensitivity analyses

We applied the criteria to months 3–26 and months 27–50 before interview, using the same bootstrap replicates for both (Table 7; S20 Table). In the main window, stopping while still in need rose by 0.14 per 100 user-months (−0.08 to 0.36), an interval that included zero; switching did not fall (change 0.08 per 100 user-months; −0.02 to 0.19); and the percentage resuming a modern method within 12 months of stopping in need rose by 13.7 points (2.4 to 23.8), among 268 stops in 2016 and 392 in 2024–25 that began 15–26 months before interview. The criteria were therefore not met. In months 27–50, stopping while in need rose by 0.23 (0.01 to 0.44) and implied use fell by 3.6 points (0.7 to 6.5), so the criteria were met through stopping alone, provided that exits with no recorded reason are counted as still in need. Switching again did not fall (0.06; −0.07 to 0.19), and resumption rose by 8.6 points (−1.8 to 19.5) among 400 and 712 stops, without a clear change.

**Table 7.** Sensitivity of the main results, with the leaky-bucket criterion on stopping while still in need in a second window: change between 2016 and 2024–25 in observed use, implied long-run use (percentage points) and stopping while still in need (percentage points of the monthly probability), and contributions to the change in implied use (percentage points), with 95% bootstrap intervals.

|  | Observed | Implied | Stopping in need | Contribution to change in implied use |  |  |
| Analysis | use | use | (per 100 user-months) | Stopping in need | Stopping for pregnancy | Uptake at pregnancy end |
|---|---|---|---|---|---|---|
| Main analysis | −0.8 (−2.7, 1.3) | −2.1 (−5.1, 1.0) | 0.14 (−0.08, 0.36) | −0.9 (−2.4, 0.5) | −1.6* (−2.9, −0.2) | 2.1* (1.3, 2.7) |
| Months 27–50 | 0.3 (−1.6, 2.1) | −3.6* (−6.5, −0.7) | 0.23* (0.01, 0.44) | −1.4* (−2.7, −0.1) | −2.8* (−4.3, −1.4) | 1.5* (1.0, 2.2) |
| Married women | 0.9 (−1.8, 3.8) | −0.6 (−4.4, 3.3) | 0.11 (−0.12, 0.33) | −0.9 (−2.8, 1.0) | −1.8* (−3.5, −0.1) | 2.7* (1.7, 3.6) |
| Without Tigray | −0.3 (−2.4, 2.0) | −1.6 (−4.8, 1.6) | 0.13 (−0.10, 0.35) | −0.9 (−2.5, 0.7) | −1.8* (−3.1, −0.3) | 2.2* (1.4, 2.9) |
| Without Amhara | 0.2 (−2.1, 2.5) | −2.3 (−5.8, 1.2) | 0.15 (−0.12, 0.42) | −1.0 (−2.8, 0.7) | −1.8* (−3.2, −0.4) | 2.1* (1.3, 2.9) |
| Without both | 1.0 (−1.4, 3.6) | −1.7 (−5.7, 2.1) | 0.13 (−0.14, 0.42) | −0.9 (−3.0, 1.0) | −2.1* (−3.6, −0.6) | 2.3* (1.4, 3.2) |
| Unrecorded reason as pregnancy | −0.8 (−2.7, 1.3) | −2.1 (−5.1, 1.0) | 0.02 (−0.18, 0.23) | −0.2 (−1.6, 1.2) | −2.4* (−3.7, −1.0) | 2.1* (1.3, 2.7) |
| Unrecorded reason as reduced need | −0.8 (−2.7, 1.3) | −2.1 (−5.1, 1.0) | 0.02 (−0.18, 0.23) | −0.2 (−1.6, 1.2) | −1.6* (−2.9, −0.2) | 2.1* (1.3, 2.7) |
| Months 27–50, unrecorded reason as pregnancy | 0.3 (−1.6, 2.1) | −3.6* (−6.5, −0.7) | 0.04 (−0.15, 0.24) | −0.3 (−1.5, 1.0) | −3.9* (−5.4, −2.4) | 1.5* (1.0, 2.2) |
| Months 27–50, unrecorded reason as reduced need | 0.3 (−1.6, 2.1) | −3.6* (−6.5, −0.7) | 0.04 (−0.15, 0.24) | −0.3 (−1.5, 1.0) | −2.8* (−4.3, −1.4) | 1.5* (1.0, 2.2) |

An asterisk marks an interval that excludes zero. Months 27–50 refer to the window 27 to 50 months before interview. In the last four rows, exits with no recorded reason are treated as wanting pregnancy or as reduced need. All three criteria in both windows are in S20 Table, and all other analyses in S19 Table.

That finding did not hold when exits with no recorded reason were taken out of the group still in need. In months 27–50, stopping while in need changed by 0.04 per 100 user-months (−0.15 to 0.24) whether these exits were treated as wanting pregnancy or as reduced need, and its contribution to implied use was −0.3 (−1.5 to 1.0), against −1.4. The first criterion was therefore not met in either window under either alternative; in months 3–26 the change was 0.02 (−0.18 to 0.23). The result for months 27–50 thus depends on the classification of exits with no recorded reason alone, since heavy bleeding, a method-related reason, was counted as still in need in all analyses. Resumption after stopping in need was recomputed under these classifications and rose in every version.

The two windows did not differ clearly. The rise in stopping while in need was 0.09 per 100 user-months larger in the earlier window (−0.15 to 0.34), the rise in resumption 5.0 points smaller (−18.9 to 8.6), and the fall in implied use 1.5 points larger (−4.9 to 1.6). The contributions of stopping while in need (−0.5; −2.0 to 1.1) and of stopping to become pregnant (−1.2; −3.2 to 0.6) were also not clearly different between windows. In both windows the contribution of stopping to become pregnant was larger than that of stopping while in need. Using every stop in each window, with the later months of recent stops censored at interview, gave a similar rise in 12-month resumption (11.1 points; 2.0 to 19.3 in months 3–26, and 8.6; −1.8 to 19.5 in months 27–50).

In the sensitivity analyses, the positive contribution of uptake after pregnancy appeared in every analysis, and in every specification of the decomposition its coefficient part was clear whereas its composition part often included zero (Table 7; S19 Table; S5 Table). The contribution of stopping to become pregnant was negative in every analysis, with an interval excluding zero except at ages 15–24, and its coefficient part was clear except with wealth quintiles in place of the score and in months 27–50 (S19 Table; S5 Table).

Uptake by non-users contributed negatively throughout but its interval always included zero, and it was close to zero among married women, who also showed no composition part, in keeping with union composition as one source of the change among all women, while no analysis showed a clear difference in observed use (S19 Table; S5 Table). The result for stopping while still in need was less stable: it depended on the window, being clear in months 27–50 and in some separate 12-month windows but not in others, and on classifying exits with no recorded reason as wanting pregnancy, which moved its contribution towards zero and that of stopping to become pregnant further from it (S19 Table; S6 Table). Removing exits recorded as method failure, which were a similar share of exits in both surveys and nearly all followed by pregnancy, and restricting to women resident at least three years left the main results essentially unchanged (S19 Table).

Exits from modern use with no recorded reason, or recorded as heavy bleeding (absent in 2016), are classified as still in need, and the classification of the former changes the result for stopping while in need (S10 Table). Resumption after stopping rose under every classification, so the third criterion was not met (S22 Table). Omitting residence, adding calendar quarter or restricting to factors fixed or defined month by month left the decomposition largely unchanged (S5 Table). The implied change differed by age, but age-standardised results kept the order of the contributions (S12 Table), and stopping was concentrated early in an episode of use (S13 Table). The fall in the share wanting no more children was partly offset by a rise in the share declared infecund, so part of it is a movement between answers (S1 Table; S14 Table).

## Discussion

This study set out to explain why modern contraceptive use in Ethiopia did not increase between the 2016 and 2024–25 surveys. It estimated the contribution of each movement into and out of modern use to the difference between the two periods, tested whether more women stopping while still in need, and so remaining without a method, explained the plateau, and examined how far the changes reflect who the women were, delivery care, place of residence and the surrounding community. Modern contraceptive use was much the same in the two periods, but the movements beneath it differed. The main analysis did not support a leakier bucket as the explanation, although the verdict is not firm. Stopping while still in need and entry by non-users both moved in the unfavourable direction, with too much uncertainty to say that either changed, whereas the clearest changes were a gain in uptake right after pregnancy, largely matched by the shift towards facility delivery, and more women stopping in order to become pregnant. The national plateau probably conceals weaker use among rural women, through weaker entry by non-users and more stopping to become pregnant, offset by a rising urban share of women and by the gain after pregnancy. The added factors and the characteristics of the surrounding community explained little of the change. The results point to a fall in use among rural women, but they do not prove it. Observed rural use did not change clearly, the rise in the urban share may partly reflect different classifications of urban areas in the two surveys, and adjusting for the urban share cannot correct for differences in which women were surveyed within each area.

The comparison is between two periods and not a trend. The years between are unobserved, and the 2019 mini survey [5] suggests that use may have risen and fallen in between, so a plateau describes two similar levels and the movements we estimate need not have been steady. The earlier 2024–25 window coincides with the COVID-19 pandemic, which briefly reduced family planning visits in urban facilities [55] and affected reproductive health funding and services [24]; with the war in northern Ethiopia from November 2020, which damaged health facilities and disrupted maternal health services in Tigray [26, 56]; and with declining external funding for family planning, including the loss of United States funding for some non-governmental providers under the expanded Global Gag Rule, in force until January 2021 [23, 57], and plateaued or declining development funds for contraceptive commodities [58]. Part of any reversal after 2019 may lie in those years, but we cannot attribute any change to them. The plateau appears among both all women and currently married women, and the weaker entry by non-users among all women partly reflects the larger share of women never in union.

We considered several explanations that need not exclude one another. Lower demand receives partial support: total demand and the wish to limit births fell, the wish for a child soon rose, and stopping to become pregnant increased, as would be expected if preferences had changed [7]. However, pregnancy among non-users fell, although we had expected it to rise. The fall in the wish to limit births appeared at every number of births alongside a rise in the share declared infecund, which suggests that part of it reflects how the questions were asked or recorded and not a change in preferences; the fall in total demand should be read with that caution.

The leaky bucket explanation [8], in which stalled prevalence reflects losses among women who already use a method, did not meet the criteria specified for the main analysis, but this conclusion is not firm. The evidence on stopping while still in need depended on the window and on the classification of exits with no recorded reason. These exits were concentrated among exits followed immediately by pregnancy and in a minority of areas. Much of the increase in stopping occurred in the first months of use, including stopping to become pregnant. Because women generally start a method to avoid or delay pregnancy, some early stops recorded as stopping to become pregnant may be discontinuations for side effects, or method failures, that were later reported as a wish for pregnancy, since reported reasons can be shaped by later events or intentions [59]. Such misclassification would blur the distinction between a change in demand and a leakier bucket, and a modest increase in losses from use cannot be excluded. These losses are also important in themselves: most women who stopped while in need had not resumed a modern method within a year, and stopping increased within the main methods. Earlier studies of discontinuation in Ethiopia used the 2016 survey alone and described the characteristics of women who stopped [14, 16]. By comparing the 2016 and 2024–25 surveys, we show how stopping changed over time and how often women who stopped while still in need returned to a modern method afterwards.

Evidence for a weaker tap was confined to women who were not using a method and had not recently been pregnant, and it was concentrated among rural women; among urban women, entry by non-users was if anything stronger. The division of the change in this flow between composition (who the women were) and coefficients (what happened to women with similar characteristics) depended on the reference coefficients, so the decomposition of this flow is inconclusive. In contrast, uptake during and immediately after pregnancy increased clearly, and in the main decomposition coefficients accounted for more of the change than composition under every reference we tried. Earlier Ethiopian decompositions attributed most of the change in unmet need between 2005 and 2016 [30] and in modern contraceptive use between 2014 and 2019 [31] to coefficients rather than composition. Our results are not directly comparable with these studies, because they concern monthly movements over a different period, but they suggest that the balance between composition and coefficients differs between flows.

Delivery care helps to describe the gain in uptake after birth. Births in health facilities rose substantially, and uptake was far higher after facility than after home delivery in both surveys, consistent with earlier analyses of the 2016 survey that found higher odds of postpartum contraceptive use after facility delivery [33, 34]. Without adjustment, the shift towards facility delivery matched part of the rise in uptake in the month after birth and most of the rise at six and 12 months, whereas uptake within a year of home births did not change clearly. This suggests that the gain at longer intervals arose mainly because more women delivered in facilities, and less because uptake increased after a given kind of delivery. It should not be read as the effect of delivering in a facility: after adjustment, place of delivery accounted for a much smaller part, and women who deliver in facilities may differ in ways we did not measure. Counselling after delivery, including at child immunisation visits, has been associated with higher postpartum uptake in Ethiopia, whereas counselling at antenatal visits alone has not [35, 60], and postpartum family planning use did not decline among women who gave birth early in the COVID-19 pandemic [25]. Few women in 2024–25 received a method within two days of a facility birth, so most early adoption occurred after that period or was not recorded as received then.

Place mattered for flows into and out of use: women living in areas where other women used modern methods more often were more likely to start and less likely to stop. This agrees with an analysis of the 2016 survey, which found unscheduled discontinuation to be more likely in communities with low contraceptive use [15], and with evidence that community characteristics are associated with contraceptive use [36]. Area use may stand for access to services, social norms or other shared conditions, which this design cannot separate. The community variables explained little of the change between surveys, although the gap between areas in uptake during and after pregnancy remained wide in 2024–25. The individual factors also did not account for the plateau. Most of these factors describe women at interview and may follow from contraceptive use, and phone ownership and insurance more plausibly mark wealth, connectedness and the reach of community programmes than act directly on uptake. The coefficient part of the decomposition is not individual behaviour alone: it also carries differences in services, supplies and circumstances. Because the women’s files contain no data on facility readiness, stock or counselling, conditions such as stock-outs [22], reduced outreach by non-governmental providers [57] and damaged facilities in areas of conflict [26, 56] cannot be separated from changes in women’s choices.

The results point to priorities, which remain hypotheses for programmes because the analysis is observational. First, as more women deliver in facilities, counselling and a method offered before discharge and at later maternal and child health contacts could widen the gain, in line with global guidance on integrating postpartum family planning across contact points [32]. Second, a substantial share of births in 2024–25 still occurred at home or elsewhere outside facilities, and uptake within a year of these births had not clearly improved; community-based postnatal contact, which the same guidance also lists [32], should be tested as a way of reaching these mothers. Third, entry by non-users deserves attention among rural women, in whom it weakened, and in areas with low modern use and low literacy. Fourth, follow-up and prompt switching for women who stop while still wishing to avoid pregnancy remain relevant [10], because most women who stopped while in need had not resumed a modern method within a year, and stopping rose among users of injectables and, less certainly, implants. Fifth, services should expect more women to stop in order to become pregnant, and plan renewed contact with them around the next birth.

### Strengths and limitations

The study compares two national surveys with the same broad design, uses monthly histories to separate flows that prevalence figures conceal. Calendar data are retrospective, record one main reason for each discontinuation, and are subject to recall and reporting error [61]. Reasons given may be shaped by later events or intentions [59]. The two rounds differ in response categories, calendar dating, regional boundaries and coverage, and some exits in 2024–25 had no recorded reason. Residence, education and wealth were measured at interview, and union status by month relies partly on status at interview, so residence, union status and the area variables may follow from contraceptive use or from the move that goes with a union or a birth. Wealth is a relative position within each survey, so changes in absolute living standards, including the effect of price rises after 2020, are not captured, and a pooled asset index was not available. Area variables were built from the women interviewed, who may not have lived there during the whole window, although restricting to longer residence changed little. The two rounds differ in ways that we could not remove: the urban share rose by 12.5 points in a way that may partly reflect the sampling frame, and if some areas could not be surveyed in 2024–25 because of insecurity, which we could not check, the weights may not correct for them. Many category-level and subgroup estimates are reported without adjustment for multiple comparisons. Counselling and stock availability cannot be linked to discontinued episodes, and the analysis does not show that conflict, funding, the COVID-19 pandemic or service delivery caused any change.

## Conclusion

The similar level of modern contraceptive use in Ethiopia’s two recent surveys conceals changes that offset one another. Among rural women, implied long-run use fell by 5.0 points through weaker entry by non-users and more stopping to become pregnant, although observed rural use did not change clearly, while the urban share of women rose by 12.5 points; with the urban share held at its 2016 value within regions, implied use fell by 3.1 points. The comparison is between two periods about nine years apart, with the years between unobserved, so the plateau describes similar levels and not a steady course. More women began a method after a birth, a gain largely matched by the shift towards facility delivery and present among rural mothers, and more users stopped in order to become pregnant. After allowing for the different ages of women in the two surveys, the order of the contributions stayed the same, but it varied by age group: uptake after pregnancy mattered most at ages 25–34, and weaker uptake by non-users at ages 35–46. The main analysis does not support a leakier bucket as the explanation. This verdict is not firm: an earlier window met our criteria only when exits with no recorded reason were counted as still in need, the two windows did not differ clearly, and a modest increase in losses from use cannot be ruled out. In both windows the contribution of stopping to become pregnant was larger than that of stopping while in need, which was negative in both but clear only in the earlier window. Whether losses from use have risen, why entry by rural non-users weakened, why uptake after home births did not clearly improve, and how much of the gain facility care itself produced are the main questions left open.

## Data Availability

All the data files are publicly available from the DHS Program website at https://dhsprogram.com/data/available-datasets.cfm.

## Supporting information

**S1 Fig. Composition and coefficient parts of the change in each monthly flow.**

**S2 Fig. Contraceptive calendar trajectories**.

**S3 Fig. Sankey diagram of states 27, 15 and 3 months before interview.**

**S4 Fig. Monthly flow probabilities by third of enumeration areas**.

**S1 Table. Family planning indicators and fertility preferences of married women.**

**S2 Table. Monthly flow probabilities by third of enumeration areas**.

**S3 Table. Category-level contributions to the decomposition.**

**S4 Table. Adjusted odds ratios from the logistic models**.

**S5 Table. Sensitivity of the decomposition**.

**S6 Table. Flow probabilities in 12-month windows**.

**S7 Table. Sensitivity of the decomposition of uptake after birth.**

**S8 Table. Decomposition with alternative reference coefficients.**

**S9 Table. Added factors among all women interviewed, by survey**.

**S10 Table. Exits with no recorded reason or with the reason code for heavy bleeding.**

**S11 Table. Urban share of women by region and its change**.

**S12 Table. Contributions of the flows to implied use, by age.**

**S13 Table. Stopping by duration of the episode of use**.

**S14 Table. Fertility preference of married women by number of births.**

**S15 Table. Decomposition of the change in monthly stopping, by variable.**

**S16 Table. Decomposition of the change in monthly uptake, by variable**.

**S17 Table. Adjusted decomposition of the change in uptake after a live birth.**

**S18 Table. Decomposition with the added factors**.

**S19 Table. Sensitivity of the flow analysis, all analyses.**

**S20 Table. Leaky-bucket criteria in two windows**.

**S21 Table. Uptake after a live birth by residence and with the urban share fixed at 2016**.

**S22 Table. Resumption after stopping, with exits that have no recorded reason classified in three ways**.

## Acknowledgments

The author thanks the Ethiopian Statistical Service (formerly the Central Statistical Agency) and The DHS Program for providing the data.

## Notes

### Competing Interest Statement

The authors have declared no competing interest.

### Author Declarations

The original surveys were approved by the implementing institutions and ICF, and participants gave informed consent.

